# Birth prevalence of cerebral creatine deficiency syndromes predicted from 1.3 million genomes and exomes

**DOI:** 10.64898/2026.12.29.26371717

**Authors:** Aleksander A. Bogoniewski, Nicola Longo, Gerald S. Lipshutz

**Author notes:** Correspondence: Gerald S. Lipshutz MD, University of California, Los Angeles 8501G RRUMC, 757 Westwood Plaza Los Angeles, CA 90095.

## Abstract

Cerebral creatine deficiency syndromes, caused by defective creatine synthesis or transport, present with intellectual disability, epilepsy, and movement disorders. Arginine:glycine amidinotransferase (AGAT, *GATM*) and guanidinoacetate *N*-methyltransferase (GAMT) deficiencies are treatable when identified early, and GAMT deficiency has been on the US Recommended Uniform Screening Panel since 2023. Prevalence estimates for AGAT, GAMT, and SLC6A8 creatine transporter deficiency (CTD) rely on diagnosed patients or known pathogenic variants from primarily European cohorts. We analyzed 535,662 *All of Us* genomes and 807,162 gnomAD v4 exomes and genomes, classifying variants as established pathogenic, predicted loss of function, or predicted damaging. Pathogenic *GAMT* variants were carried by 1 in 430 to 1 in 720 participants, predicting 1 in 740,000 to 1 in 2.1 million affected births, consistent with newborn screening. *GATM* variants were carried by 1 in 5,600 to 1 in 20,600, predicting 1 in 127 million to 1 in 1.7 billion affected births. Additionally, *GATM* loss of function carriers had 9.6% lower creatinine. In combined cohorts, *SLC6A8* variants were carried by 1 in 7,700 to 1 in 13,800 females, predicting CTD in 1 in 15,400 to 1 in 27,700 male births, 18 times the prevalence of GAMT deficiency. Variants without prior clinical classification increased *GAMT* alleles by 82% to 171% in non-European ancestry groups and by 51% in European participants. Known pathogenic variants alone therefore likely underestimate disease burden in non-European populations and reliance on them may contribute to underdiagnosis. These estimates provide a baseline for newborn and carrier screening in a diverse population.

## Introduction

Creatine is an endogenously synthesized nitrogenous metabolite central to cellular bioenergetics, regenerating ATP during periods of high energy demand and facilitating rapid energy transport [1–3]. It is synthesized in two enzymatic steps. First, arginine:glycine amidinotransferase (AGAT; encoded by *GATM* at 15q21.1) transfers the amidino group (–C(=NH)–NH₂) from arginine to glycine to form guanidinoacetate (GAA) [4]. Guanidinoacetate *N*-methyltransferase (GAMT; encoded by *GAMT* at 19p13.3) then methylates GAA to generate creatine [5], which is imported into the brain and other tissues by the creatine transporter CRT1 (encoded by *SLC6A8* at Xq28). Pathogenic variants in these genes cause the cerebral creatine deficiency syndromes (CCDS): AGAT and GAMT deficiencies follow an autosomal recessive pattern of inheritance while creatine transporter deficiency is an X-linked disorder [6].

GAMT deficiency is a rare inborn error of creatine biosynthesis that was added to the United States Recommended Uniform Screening Panel (RUSP) in January 2023 [7, 8], although individual states initiated GAMT newborn screening as early as 2015 [9]. When both copies of *GAMT* carry loss of function variants, creatine in the brain is depleted and GAA accumulates to toxic levels. GAA is neurotoxic and lowers the seizure threshold by acting as a GABA_A_ receptor agonist, disrupting the delicate excitatory : inhibitory balance within the brain [10]. Children with GAMT deficiency typically present early in life with intellectual disability, speech delay, seizures, movement disorders, and behavioral abnormalities [6, 11].

Patients with GAMT deficiency generally respond to creatine monohydrate and L-ornithine supplementation, with some also require arginine restriction or a protein-restricted diet [11, 12]. These treatments, when effective, can prevent disease progression but cannot reverse established neurological damage [7]. In a cohort of 48 patients, four patients treated before 9 months of age had normal or near normal development, whereas most of those treated later had intellectual disability [13], demonstrating the importance of early diagnosis.

GAA can be measured in newborn dried blood spots by tandem mass spectrometry (MS/MS) [7, 14], which supported the addition of GAMT deficiency to the RUSP [15]. Newborn screening in Utah (1 affected newborn among 321,305 screened) and New York (1 among 759,246 screened) indicates a combined birth prevalence of 1 in 540,276 [7, 14]. The Health Resources and Services Administration estimates a prevalence of less than 1 in 250,000 live births [6, 16], and fewer than 150 patients have been reported in the literature [17]. These figures may underestimate true burden as diagnosis requires both biochemical and genetic testing, and symptoms overlap with other neurodevelopmental disorders.

Genetic estimates of *GAMT* carrier frequency vary widely, from 1 in 250, based on two carriers among 500 sequenced Dutch newborns [18], to 1 in 1,475, based on two insertion/deletion variants identified among 3,000 newborn blood spots screened for the common c.59G>C and c.327G>A variants [19]. Using functionally tested variants from the Exome Variant Server (http://evs.gs.washington.edu/EVS/), the carrier frequency was estimated at 1 in 812 [20]. Notably, these estimates are derived from approximately 10,000 individuals of primarily European ancestry, which does not reflect the scale or diversity of the newborns now screened in the United States.

AGAT deficiency is the rarest form of CCDS with only 16 patients from 8 families described in the largest reported series [21]. The metabolic perturbation in AGAT deficiency occurs upstream of GAA synthesis, thus plasma and urinary GAA levels are decreased; patients are highly responsive to creatine supplementation without the need to manage GAA accumulation [22, 23]; however, as in GAMT deficiency, existing neurological damage cannot be reversed [21]. Based on seven functionally characterized pathogenic *GATM* missense variants in 6,503 individuals in the Exome Variant Server, the carrier frequency was estimated at 1 in 929 and the incidence at 1 in 3,450,000 [24]. Including variants predicted to be pathogenic *in silico* among 60,706 individuals in the Exome Aggregation Consortium (ExAC) (http://evs.gs.washington.edu/EVS/) gave a carrier frequency of 1 in 1,292 [24, 25]. Separately, a small number of heterozygous *GATM* variants, mostly missense, cause an autosomal dominant renal Fanconi syndrome that progresses to kidney failure through aggregation of the mutant enzyme in the mitochondria of the proximal tubule [26].

Creatine transporter deficiency (CTD) is the most common form of CCDS which primarily affects males through an X-linked pattern of inheritance; heterozygous females range from clinically unaffected to having learning and behavioral difficulties. Pathogenic *SLC6A8* variants have been identified in approximately 1% of males with intellectual disability of unknown etiology [27], and the female carrier frequency in the general population has been estimated at a minimum of 0.024%, or approximately 1 in 4,060 [28]. However, no population-based prevalence study has been performed, and fewer than 200 patients with CTD have been reported [17]. Unlike AGAT and GAMT deficiencies, CTD does not respond to creatine supplementation [6]. Neither AGAT deficiency nor CTD is on the RUSP, and the frequency of pathogenic *GATM* and *SLC6A8* variants has not been estimated in large, diverse cohorts.

Herein, we utilized whole genome sequencing data from 535,662 participants in the National Institutes of Health (NIH) *All of Us* Research Program, which specifically recruits from communities historically underrepresented in biomedical research [29, 30], to estimate the birth prevalence of AGAT deficiency, GAMT deficiency, and CTD in the United States. We curated the variants reported in patients, replicated and combined our estimates with the independent gnomAD v4 cohort, compared them with newborn screening data, and examined the individual genotypes, health records, and serum creatinine of carriers.

## Subjects and Methods

### Data Sources

We utilized the *All of Us* Controlled Tier Curated Data Repository version 9 (CDR v9; accessed September 22, October 6, and October 19, 2026) within the Researcher Workbench [29, 30]. Allele counts, allele numbers, and annotations for single nucleotide variants and small insertions and deletions (overall and by genetic ancestry group) were taken from the short-read whole genome sequencing (srWGS) Variant Annotation Table (VAT). Genetic ancestry groups are assigned by comparing each genome with reference populations and are separate from self-reported race and ethnicity [30]. Sex at birth, diagnosis codes, and laboratory values were extracted from the CDR. Only aggregate results that met the *All of Us* Data and Statistics Dissemination Policy (counts ≥ 20) were exported [31]. All participants provided informed consent, and research within the Researcher Workbench does not require project specific Institutional Review Board review.

### Variant Selection and Classification

Variants in *GATM*, *GAMT*, and *SLC6A8* (GRCh38) were annotated on the MANE Select transcripts ENST00000396659 (*GATM*; NM_001482), ENST00000252288 (*GAMT*; NM_000156.6), and ENST00000253122 (*SLC6A8*; NM_005629) [32]. Variants classified as benign or likely benign in ClinVar [33] were removed and the remaining coding and splice variants were assigned into three tiers (Figure 1). ClinVar classifications were those in the CDR v9 VAT for *All of Us* and in the gnomAD v4.1.2 browser for gnomAD. Tier 1 (established pathogenic) included variants classified as pathogenic or likely pathogenic (P/LP) in ClinVar without a conflicting or uncertain classification, and variants reported as pathogenic in patients. Tier 2 (predicted loss of function, LoF) included stop-gained, frameshift, canonical splice site, and start-loss variants not in Tier 1. Variants expected to escape nonsense-mediated decay (in the last exon or the last 50 nucleotides of the second to last exon) were retained in the analysis and flagged [34]. Tier 3 (predicted damaging) included variants not in Tier 1 or Tier 2 that were of uncertain significance, had conflicting classifications, or were absent from ClinVar, and that met one of two thresholds. Missense variants required a Rare Exome Variant Ensemble Learner (REVEL) score of 0.773 or higher, the ClinGen threshold for moderate evidence [35, 36]. Variants within 20 nucleotides of an exon required a SpliceAI score of 0.5 or higher, the cutoff recommended by its developers [37], which is stricter than the 0.2 recommended by ClinGen for supporting evidence [38].

**Figure 1.**
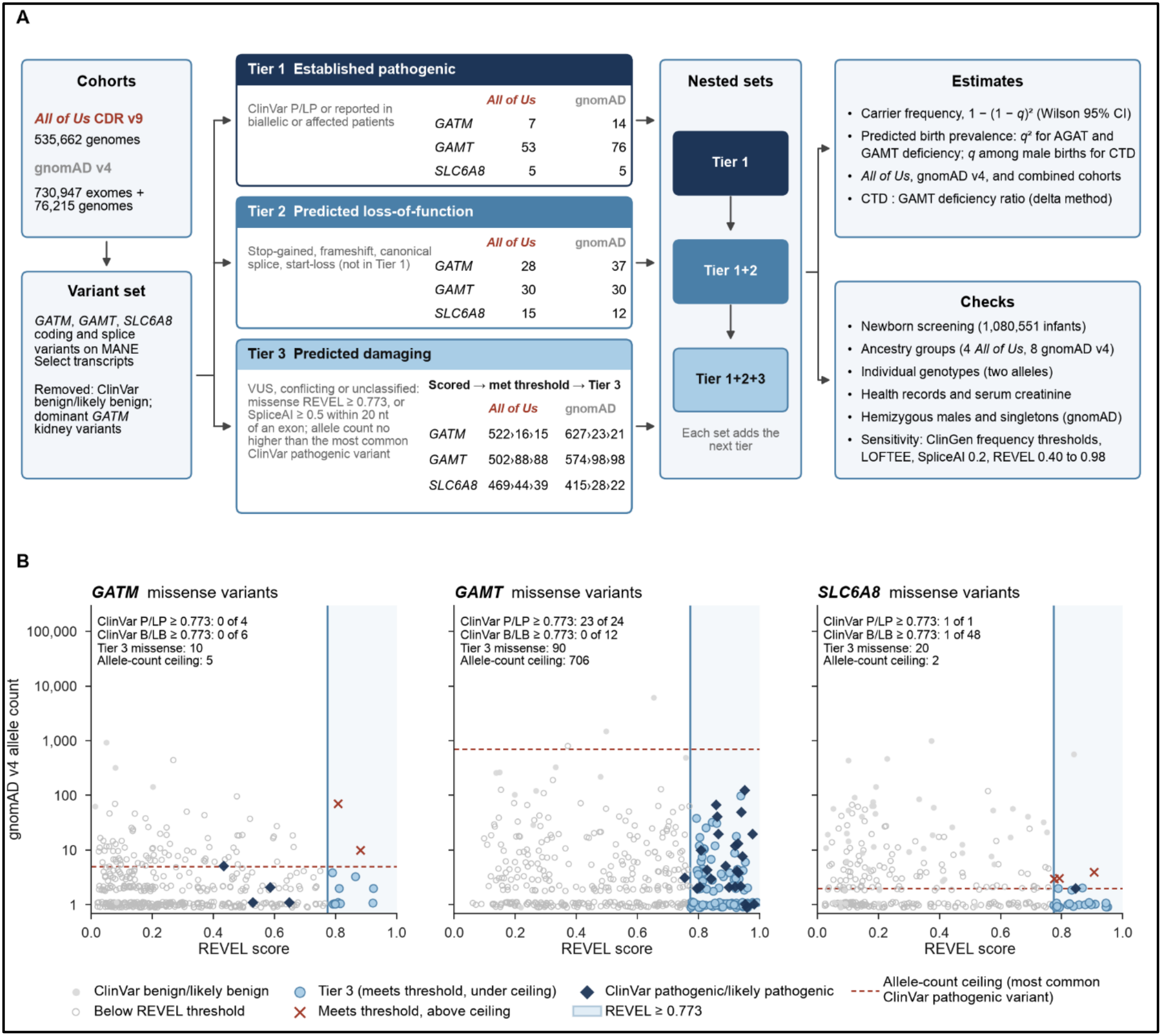
Study design and variant classification. (A) Coding and splice variants in *GATM*, *GAMT*, and *SLC6A8* from 535,662 *All of Us* genomes and 807,162 gnomAD v4 exomes and genomes were assigned to three tiers after removal of ClinVar benign or likely benign variants and dominant *GATM* kidney variants. Numbers are qualifying variants in each cohort; for Tier 3, variants meeting the REVEL, SpliceAI threshold, and under the allele count ceiling were included. The three nested sets were used to estimate carrier frequency and predicted birth prevalence. (B) REVEL score and gnomAD v4 allele count of every missense variant that passed quality filters. Light blue shading, REVEL ≥ 0.773; dashed line, allele count ceiling (the most common ClinVar pathogenic variant in each gene); diamonds, ClinVar pathogenic or likely pathogenic; filled gray circles, ClinVar benign or likely benign; open circles, below the REVEL threshold; blue circles, Tier 3; crosses, above the ceiling. Points with identical counts are offset slightly. Variants qualifying through SpliceAI alone are listed in Supplementary Table S2.

Two frequency filters were applied: Tier 2 and Tier 3 variants had to have an allele frequency below 0.5%; none exceeded 0.007% in gnomAD v4. In addition, a Tier 3 variant was included only if its allele count was no higher than that of the most common ClinVar pathogenic variant in the same gene and cohort (meeting the allele-count ceiling). Variants that were LoF only on the alternative *GAMT* isoform (ENST00000447102) were excluded. Estimates were calculated for three nested sets: Tier 1, Tier 1+2, and Tier 1+2+3.

Variants reported in patients were curated from the Leiden Open Variation Database [39], the ClinGen Cerebral Creatine Deficiency Syndromes Variant Curation Expert Panel, and published case reports and series, including the largest series for each disorder; the sources of each variant are listed in Supplementary Table S1. We included variants found in the homozygous or compound heterozygous state in patients with biochemically confirmed AGAT deficiency (9 variants) [21] or GAMT deficiency (58 variants) [13], and variants in patients with CTD (76 variants, 71 of which could be placed on the coding sequence) [40] (**Supplementary Table S1**). Fourteen heterozygous *GATM* variants reported in autosomal dominant renal Fanconi syndrome (13 missense and one splice variant, two of them classified as variants of uncertain significance by their authors) [26] were analyzed separately (**Supplementary Table S1**). Seven *GATM* missense variants that reduced AGAT activity in functional assays but have not been reported in patients [24] were not added to Tier 1 as they did not meet the inclusion requirements. REVEL and SpliceAI scores of all variants are given in Supplementary Table S2.

Calls that represented a single complex allele were counted once: the three *GAMT* insertions c.241_242insATCAT, c.244_245insGGTG, and c.245_246insAGGAGGAT, were always called together and were merged; the *GATM* call c.294_295insT was also counted as a single call; the *GAMT* nonsense call c.147T>G p.(Tyr49Ter) was removed as it was called together with c.145T>G in the same codon, and the two changes together encode a missense change rather than a stop codon.

### Carrier Frequency and Predicted Birth Prevalence

For *GATM* and *GAMT*, the pathogenic allele frequency (*q*) was the sum of the allele counts of qualifying variants divided by their median allele number, with Wilson 95% confidence intervals (CI) [41]. Assuming Hardy-Weinberg equilibrium, the carrier frequency was calculated as 1 - (1 - *q*)^2^ and the predicted birth prevalence as *q*^2^. This genetic prevalence assumes that every qualifying allele is fully penetrant and does not include *de novo* variants [42]. For *SLC6A8*, which is X-linked, female carriers and hemizygous males were counted from individual genotypes, *q* was estimated as female carriers / (2 × females), and the predicted prevalence of CTD is *q* among male births, or *q* / 2 among all births. For all analyses, estimates were calculated overall and for the African (AFR), admixed American (AMR), and European (EUR) genetic ancestry groups; the East Asian, Middle Eastern, South Asian, and other or unassigned groups were combined to meet the *All of Us* small count policy.

### Individual Genotypes

Genotypes of qualifying variants were read from the srWGS exome region PLINK files. Where an insertion and a deletion at the same position had mirror image alleles, we used the orientation whose carrier count matched the VAT. Calls within 5 bp of each other were evaluated as possible parts of one complex allele. For *SLC6A8*, which lies outside the pseudoautosomal regions, males with a qualifying genotype were classified as hemizygous, and heterozygous calls in males were flagged as possible artifacts. Variants carried by hemizygous males were reviewed for exon, consequence, and presence in females, and the female carrier frequency was recalculated without them.

### Health Record Phenotypes

Diagnosis codes (ICD-9-CM and ICD-10-CM) were grouped into seven neurodevelopmental and metabolic categories and four kidney categories (Supplementary Table S3). Neurodevelopmental and metabolic diagnoses were examined in participants with two qualifying *GATM* or *GAMT* alleles, *SLC6A8* hemizygous males, and carriers of *GAMT* c.147T>G, some of whom also carried the pathogenic frameshift c.491dup and were compared with all participants with health records (males only for *SLC6A8*). Kidney diagnoses were examined in carriers of the dominant renal Fanconi syndrome variants, of *GATM* missense variants (allele frequency below 0.5%) with any REVEL score and with a REVEL score of 0.773 or higher, and of Tier 1+2 variants.

### Serum Creatinine

Creatinine measurements in serum or plasma (LOINC 2160-0 and 14682-9) or blood (38483-4) were converted to mg/dL (µmol/L divided by 88.42). Values outside 0.2 to 15 mg/dL were excluded as likely errors, and each participant’s median value between 18 and 100 years of age was used. Participants with chronic kidney disease, dialysis, or kidney transplant (ICD-10-CM N18, N19, Z99.2, Z94.0; ICD-9-CM 585, 586, V45.1, V42.0) were excluded. Log-transformed creatinine was compared between carriers and non-carriers by linear regression adjusted for age, age squared, sex at birth, and the first 10 genetic principal components, with heteroskedasticity-robust (HC1) standard errors, and reported as the percent difference, (eβ - 1) × 100. *SLC6A8* was analyzed separately in heterozygous females and hemizygous males. In sensitivity analyses, the 0.2 mg/dL lower limit was removed, the upper age limit was raised to 120 years, and, for *GATM*, participants with kidney disease were included.

### Replication in gnomAD v4

Allele counts for *GATM*, *GAMT*, and *SLC6A8* were obtained from the gnomAD browser, version 4.1.2 [43, 44]. GnomAD v4 includes exomes from 730,947 and genomes from 76,215 individuals and does not include *All of Us* participants, thus the two cohorts were treated as independent. The same tiers were applied using the gnomAD REVEL and SpliceAI annotations, with the allele count ceiling set in gnomAD. GnomAD ancestry groups were mapped to the *All of Us* groups: AFR (African/African American), AMR (admixed American), EUR (non-Finnish European, Finnish, and Ashkenazi Jewish), and other (East Asian, Middle Eastern, South Asian, Amish, and remaining individuals who do not group with any reference population).

*GATM* and *GAMT* cohorts were compared by Pearson’s chi-square test with Yates’ continuity correction on qualifying allele counts. For *SLC6A8*, the number of female carriers in *All of Us* was compared with the value from the gnomAD allele frequency, 2*q*(1 - *q*), by a two-sided binomial test. Combined estimates summed the allele counts and allele numbers of both cohorts (for *SLC6A8*, the *All of Us* female carriers, and female X chromosomes). Where an *All of Us* count was masked (1 to 19), the combined estimate was provided as the range across the potential values.

The ratio of the predicted prevalence of CTD to that of GAMT deficiency, both per birth, was calculated for each tier and cohort, with 95% CI by the delta method on the log scale. *GAMT* estimates were also calculated for the gnomAD v4 ancestry groups, and the contribution of each recurrent variant was expressed as a percentage of the qualifying alleles in each group.

Three analyses utilized unmasked gnomAD v4 variant-level counts to evaluate deleterious variants. First, for *SLC6A8*, the expected number of hemizygous males for each variant class was calculated from the proportion of synonymous alleles carried by hemizygous males and compared with the observed number by a one-sided Poisson test, with a Poisson 95% CI for the observed to expected ratio. Second, the proportion of variants observed once (singletons) was compared between variant classes and was not adjusted for mutation rate [43, 44]. Third, the carrier frequency of each gene was calculated for REVEL thresholds from 0.40 to 0.98, including the ClinGen thresholds for supporting (0.644), moderate (0.773), and strong (0.932) evidence [35, 36], and compared with the carrier frequency implied by newborn screening for *GAMT* and with published estimates from functionally characterized variants for *GATM* (1 in 929) [24] and *SLC6A8* (1 in 4,060 females) [28].

Four sensitivity analyses were performed in gnomAD v4 (**Supplementary Table S4**). First, the allele count ceiling was replaced with the gene-specific population frequency thresholds of the ClinGen expert panel [17], which were derived by the method of Whiffin et al. [45] from the prevalence, mode of inheritance, and maximum allelic contribution of each disorder. Tier 3 variants were excluded if they had an allele frequency above 0.001 in any group with more than 2,000 alleles (*GAMT*); a group maximum filtering allele frequency above 0.0001 (*GATM*); or a group maximum filtering allele frequency of 0.0002 or higher or two or more hemizygous males (*SLC6A8*). Second, Tier 2 was restricted to high-confidence LoF variants by the Loss-Of-Function Transcript Effect Estimator (LOFTEE) [43, 44], which does not evaluate start-loss variants. Third, the SpliceAI threshold was lowered to 0.2 [38]. Fourth, the combined allele frequency was calculated as the sum of the allele frequencies of individual variants [42].

### Comparison with Newborn Screening

The number of GAMT deficiency cases expected among the 1,080,551 newborns screened in Utah and New York [7, 14] was calculated for each tier and cohort, and the probability of observing two or more cases was calculated from the Poisson distribution, which was also used for the 95% CI of observed prevalence. The carrier frequency implied by newborn screening was calculated from the observed prevalence and its confidence limits, with *q* equal to the square root of the prevalence.

### Data Dissemination and Software

Counts of 1 to 19 are reported as <20, and estimates derived from them are not reported [31]; cells from which a masked count could be recovered by subtraction were also masked. Analyses were performed in Python 3.10.7 with pandas 2.3.3, NumPy 2.2.6, SciPy 1.15.3, and statsmodels 0.15.0, and figures were made with matplotlib 3.11.1 using exon structures from Ensembl.

## Results

### Pathogenic Variants in GATM, GAMT, and SLC6A8 in All of Us and gnomAD v4

Among 535,662 participants (324,751 female and 205,634 male at birth), we identified 50 qualifying *GATM* variants, 171 *GAMT* variants, and 59 *SLC6A8* variants (**Supplementary Table S5**). These were classified as 7 tier 1, 28 tier 2, and 15 tier 3 in *GATM*; 53 tier 1, 30 tier 2, and 88 tier 3 in *GAMT*; and 5 tier 1, 15 tier 2, and 39 tier 3 in *SLC6A8*. Literature review added one *GATM* and nine *GAMT* variants to Tier 1 that were not P/LP in ClinVar. Most Tier 2 variants were absent from ClinVar (27 of 28 in *GATM*, 24 of 30 in *GAMT*, and 15 of 15 in *SLC6A8*), and 2 (*GATM*), 9 (*GAMT*), and 4 (*SLC6A8*) were expected to escape nonsense-mediated decay. The allele count ceiling removed one *GATM* and five *SLC6A8* variants. It was set by c.327G>A in *GAMT* (220 carriers) and by variants with fewer than 20 carriers in *GATM* and *SLC6A8*.

Of the variants reported in patients, *All of Us* participants carried 4 of 9 AGAT deficiency variants, 37 of 58 GAMT deficiency variants, and 3 of 71 CTD variants; gnomAD v4 contained 6, 43, and 3 (**Figure 2**). None of the 14 dominant kidney *GATM* variants were observed in either cohort. In gnomAD v4, the REVEL threshold separated known pathogenic from benign missense variants in *GAMT* and *SLC6A8* (**Figure 1B**). It was met by 23 of 24 pathogenic and none of 12 benign *GAMT* variants, and by only 1 of 48 benign *SLC6A8* variants. However, it was not met by any of the four pathogenic *GATM* missense variants (REVEL 0.43 to 0.65), thus Tier 3 may miss pathogenic *GATM* missense variants.

**Figure 2.**
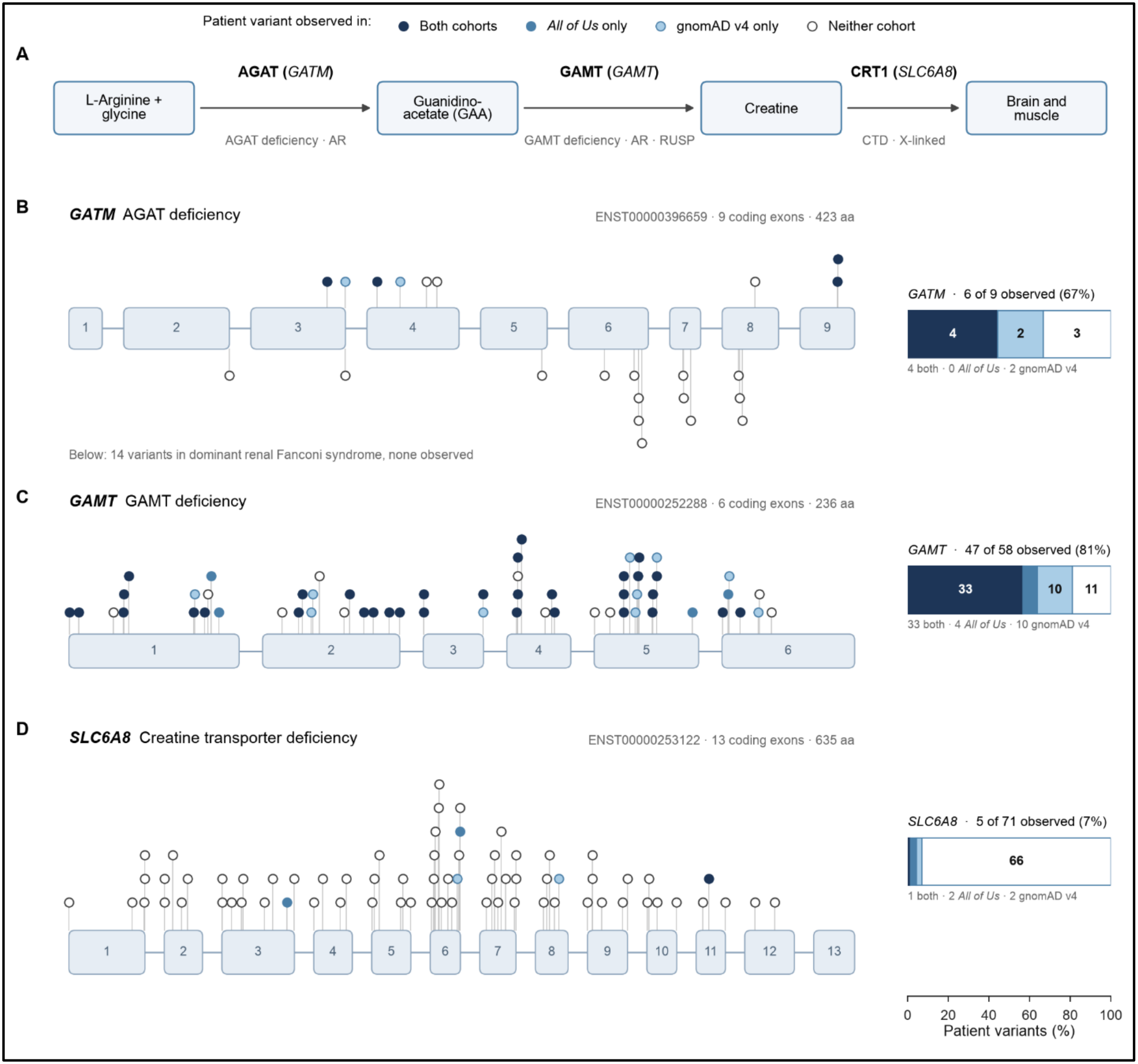
Variants reported in patients and their presence in All of Us and gnomAD v4. (A) Creatine synthesis and transport, with the enzyme, gene, and disorder at each step. AR, autosomal recessive; RUSP, Recommended Uniform Screening Panel. (B–D) Patient variants on the coding exons of the MANE Select transcripts of *GATM* (B; ENST00000396659), *GAMT* (C; ENST00000252288), and *SLC6A8* (D; ENST00000253122); exons are to scale and introns are shown at a fixed width. Variants above each gene are from patients with AGAT deficiency, GAMT deficiency, or creatine transporter deficiency (CTD); variants below *GATM* are from patients with dominant renal Fanconi syndrome. Dark blue, carried in both cohorts; medium blue, *All of Us* only; light blue, gnomAD v4 only; open, neither. Stacked markers illustrate nearby positions, not frequency. Bars indicate the number of variants in each category. Five *SLC6A8* variants that could not be placed on the coding sequence are not shown. Carrier counts are not shown in accordance with the *All of Us* Data and Statistics Dissemination Policy [31].

### The Predicted Prevalence of GAMT Deficiency Is Consistent with Newborn Screening

*GAMT* Tier 1 variants were carried by 1 in 722 participants (95% CI, 1 in 776 to 1 in 672), predicting a birth prevalence of 1 in 2.08 million (95% CI, 1 in 2.41 million to 1 in 1.81 million) (**Table 1**, **Figure 3B**). Inclusion of predicted LoF variants increased the carrier frequency to 1 in 663 (95% CI, 1 in 710 to 1 in 619) and the predicted prevalence to 1 in 1.76 million (95% CI, 1 in 2.02 million to 1 in 1.53 million), and further inclusion of predicted damaging variants to 1 in 430 (95% CI, 1 in 455 to 1 in 407) and 1 in 740,000 (95% CI, 1 in 827,000 to 1 in 662,000), respectively. In gnomAD v4, *GAMT* carrier frequencies were higher in each tier (1 in 452, 1 in 436, and 1 in 344; *p* < 1 × 10^−9^), predicting prevalences of 1 in 815,000, 1 in 759,000, and 1 in 473,000 births, and combining the two cohorts resulted in predicted prevalences of 1 in 1.13 million, 1 in 1.02 million, and 1 in 559,000 births per tier, respectively (**Table 1**). These differences in prevalence were largely confined to participants of European genetic ancestry.

**Figure 3.**
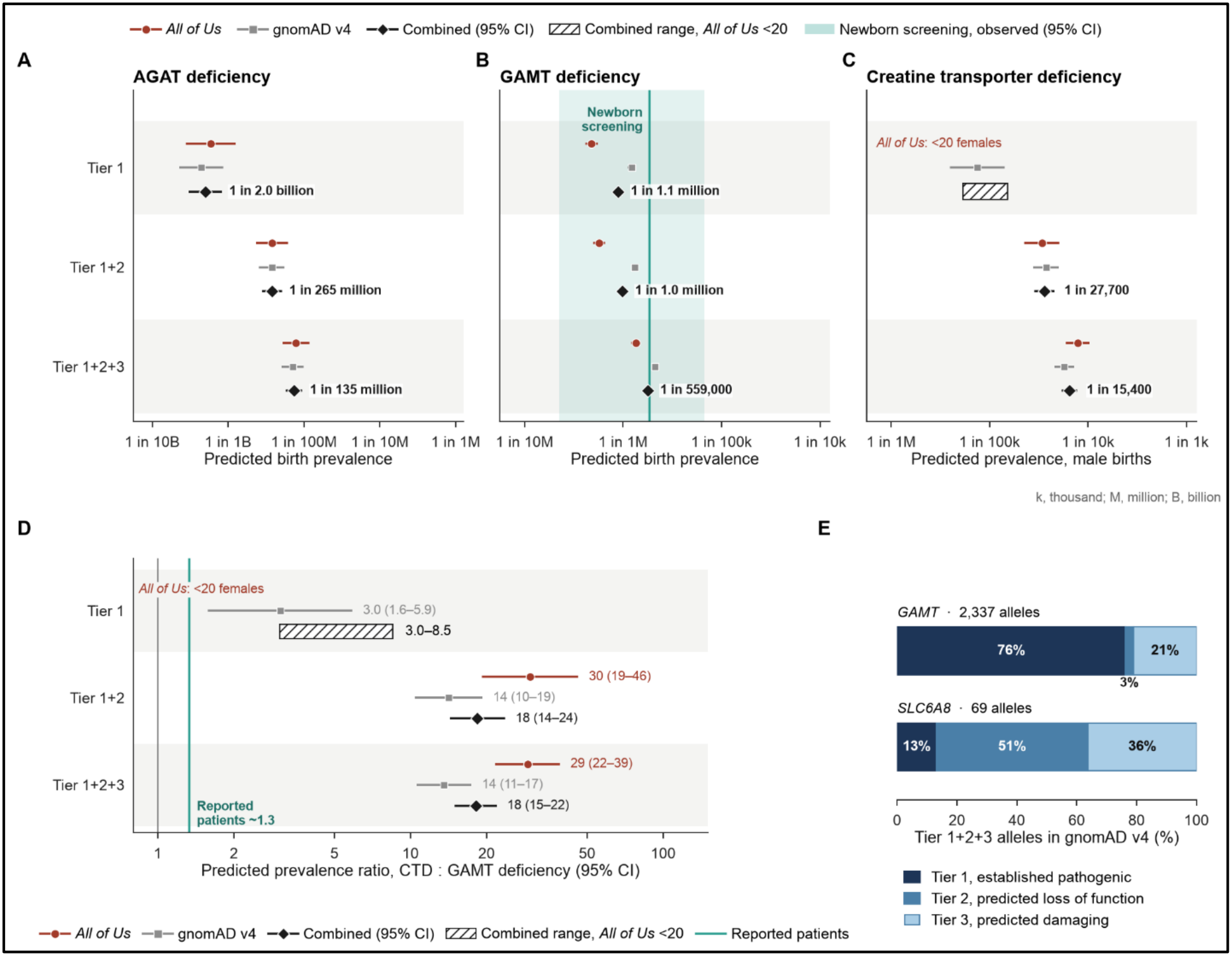
Predicted birth prevalence of AGAT deficiency, GAMT deficiency, and creatine transporter deficiency (CTD). **(A–C)** Predicted prevalence (q^2^ for AGAT and GAMT deficiency; q among male births for CTD, excluding de novo variants) for each tier in All of Us, gnomAD v4, and the combined cohorts, with 95% confidence intervals; combined estimates are labeled. In **(B),** the solid line and band illustrates the prevalence observed in newborn screening in Utah and New York (2 of 1,080,551 newborns; 95% CI) [7, 14]. Hatched, range across the possible masked All of Us counts (Tier 1 CTD, fewer than 20 female carriers). **(D)** Ratio of the predicted prevalence of CTD to GAMT deficiency, both per birth, for Tier 1, Tier 1+2, and Tier 1+2+3 variants, with 95% CI by the delta method. The vertical line marks the ratio among reported patients, approximately 1.3 (fewer than 200 with CTD and fewer than 150 with GAMT deficiency) [17]. **(E)** Share of Tier 1+2+3 alleles in gnomAD v4 from Tier 1 (established pathogenic), Tier 2 (predicted loss of function), and Tier 3 (predicted damaging) variants.

**Table 1.** Carrier frequency and predicted birth prevalence of GATM, GAMT, and SLC6A8 variants in All of Us, gnomAD v4, and both cohorts combined. Tier 1, ClinVar pathogenic or likely pathogenic (P/LP) variants and variants reported in patients; Tier 2 adds predicted loss of function variants; Tier 3 adds predicted damaging variants (missense with REVEL ≥ 0.773, or SpliceAI ≥ 0.5 within 20 nucleotides of an exon) below the allele-count ceiling. For *GATM* and *GAMT*, allele number is the median across qualifying variants, and carrier frequency and predicted birth prevalence are derived from the pathogenic allele frequency (*q*) under Hardy-Weinberg equilibrium. For *SLC6A8*, *All of Us* alleles are heterozygous females, allele number is the number of female X chromosomes, and predicted prevalence is among male births (*q*). Confidence intervals are Wilson 95% intervals. Counts of 1 to 19 are shown as <20 and their estimates are suppressed. †Range across the possible masked *All of Us* counts. M, million; REVEL, Rare Exome Variant Ensemble Learner.

| **Gene, tier, and cohort** | **Alleles** | **Allele number** | **Carrier frequency (95% CI)** | **Predicted birth prevalence (95% CI)** |
|---|---|---|---|---|
| ***GATM*, Tier 1 (established pathogenic)** |  |  |  |  |
| *All of Us* | 26 | 1,071,254 | 1 in 20,601 (14,060–30,187) | 1 in 1.70 billion (0.79–3.64 billion) |
| gnomAD v4 | 34 | 1,613,955 | 1 in 23,735 (16,986–33,165) | 1 in 2.25 billion (1.15–4.40 billion) |
| Combined | 60 | 2,685,209 | 1 in 22,377 (17,386–28,800) | 1 in 2.00 billion (1.21–3.32 billion) |
| ***GATM*, Tier 1+2 (adding predicted loss of function)** |  |  |  |  |
| *All of Us* | 66 | 1,071,224 | 1 in 8,116 (6,380–10,324) | 1 in 263 M (163–426 M) |
| gnomAD v4 | 99 | 1,613,830 | 1 in 8,151 (6,696–9,922) | 1 in 266 M (179–394 M) |
| Combined | 165 | 2,685,054 | 1 in 8,137 (6,986–9,477) | 1 in 265 M (195–359 M) |
| ***GATM*, Tier 1+2+3 (adding predicted damaging)** |  |  |  |  |
| *All of Us* | 95 | 1,071,230 | 1 in 5,638 (4,613–6,892) | 1 in 127 M (85.1–190 M) |
| gnomAD v4 | 136 | 1,613,839 | 1 in 5,933 (5,017–7,018) | 1 in 141 M (101–197 M) |
| Combined | 231 | 2,685,069 | 1 in 5,812 (5,109–6,611) | 1 in 135 M (104–175 M) |
| ***GAMT*, Tier 1 (established pathogenic)** |  |  |  |  |
| *All of Us* | 742 | 1,071,206 | 1 in 722 (672–776) | 1 in 2.08 M (1.81–2.41 M) |
| gnomAD v4 | 1,782 | 1,608,302 | 1 in 452 (431–473) | 1 in 815,000 (742,000–894,000) |
| Combined | 2,524 | 2,679,508 | 1 in 531 (511–552) | 1 in 1.13 M (1.04–1.22 M) |
| ***GAMT*, Tier 1+2 (adding predicted loss of function)** |  |  |  |  |
| *All of Us* | 808 | 1,071,206 | 1 in 663 (619–710) | 1 in 1.76 M (1.53–2.02 M) |
| gnomAD v4 | 1,846 | 1,607,734 | 1 in 436 (416–456) | 1 in 759,000 (692,000–831,000) |
| Combined | 2,654 | 2,678,940 | 1 in 505 (486–525) | 1 in 1.02 M (0.94–1.10 M) |
| ***GAMT*, Tier 1+2+3 (adding predicted damaging)** |  |  |  |  |
| *All of Us* | 1,245 | 1,071,174 | 1 in 430 (407–455) | 1 in 740,000 (662,000–827,000) |
| gnomAD v4 | 2,337 | 1,608,017 | 1 in 344 (331–359) | 1 in 473,000 (437,000–513,000) |
| Combined | 3,582 | 2,679,191 | 1 in 374 (362–387) | 1 in 559,000 (524,000–597,000) |
| ***SLC6A8* (X-linked; female carriers), Tier 1 (established pathogenic)** |  |  |  |  |
| *All of Us* | <20 | 649,502 | Suppressed | Suppressed |
| gnomAD v4 | 9 | 1,202,036 | 1 in 66,780 (35,135–126,929) | 1 in 133,560 males (70,269–253,858) |
| Combined | 10–28† | 1,851,538 | 1 in 92,577 to 1 in 33,063† | 1 in 185,154 to 1 in 66,126 males† |
| ***SLC6A8*, Tier 1+2 (adding predicted loss of function)** |  |  |  |  |
| *All of Us* | 22 | 649,502 | 1 in 14,761 (9,749–22,351) | 1 in 29,523 males (19,498–44,703) |
| gnomAD v4 | 44 | 1,178,534 | 1 in 13,393 (9,978–17,978) | 1 in 26,785 males (19,954–35,954) |
| Combined | 66 | 1,828,036 | 1 in 13,849 (10,887–17,617) | 1 in 27,698 males (21,773–35,234) |
| ***SLC6A8*, Tier 1+2+3 (adding predicted damaging)** |  |  |  |  |
| *All of Us* | 51 | 649,502 | 1 in 6,368 (4,844–8,371) | 1 in 12,735 males (9,687–16,743) |
| gnomAD v4 | 69 | 1,202,305 | 1 in 8,713 (6,885–11,025) | 1 in 17,425 males (13,770–22,050) |
| Combined | 120 | 1,851,807 | 1 in 7,716 (6,453–9,225) | 1 in 15,432 males (12,907–18,451) |

Newborn screening in Utah and New York identified two affected infants among 1,080,551 newborns at an observed prevalence of 1 in 540,276 (95% CI, 1 in 4.46 million to 1 in 150,000) [7, 14]. None of the predicted prevalences differed significantly from this figure (**Figure 3B**, **Supplementary Table S6**). With the *All of Us* estimates, 0.52, 0.61, and 1.46 cases were expected for the three tiers, respectively and thus the two observed cases were 3.9, 3.3, and 1.4 times more than expected (*p* = 0.096, 0.13, and 0.43); with gnomAD v4, 1.33, 1.42, and 2.28 cases were expected (*p* = 0.38, 0.42, and 0.67). The observed prevalence in newborn screening corresponds to a *GAMT* carrier frequency of approximately 1 in 368 (95% CI, 1 in 1,056 to 1 in 194).

No participant was homozygous for a qualifying *GATM* or *GAMT* variant or carried two qualifying variants in the same gene, and no homozygotes were observed in gnomAD v4 (**Supplementary Table S7**), consistent with the 0.3 to 0.7 individuals with GAMT deficiency and fewer than 0.01 with AGAT deficiency expected among 535,662 participants. The *GAMT* nonsense call c.147T>G, absent from ClinVar and gnomAD, was called in some participants together with c.145T>G p.(Tyr49Asp) in the same codon; together, the two changes encode p.(Tyr49Glu) rather than a stop codon. Fewer than 20 participants carried c.147T>G together with the pathogenic frameshift c.491dup p.(Val165ArgfsTer26); as genotypes are not phased, we could not determine whether these were on the same chromosome, and none of these participants had health record data.

### Known Pathogenic Variants Underestimate GAMT Deficiency in Non-European Ancestry Groups

*GAMT* Tier 1 carrier frequency was highest in the European group (1 in 555; 95% CI, 1 in 605 to 1 in 509) and lower in the African (1 in 937), admixed American (1 in 1,083), and combined other groups (1 in 1,549), with non-overlapping confidence intervals (**Figure 4A**, **Supplementary Table S8**). Adding variants without prior clinical classification increased qualifying alleles by 51% in the European group (513 to 773), by 103% in the African (101 to 205), 82% in the admixed American (90 to 164), and 171% in the combined other groups (38 to 103). With all three tiers, carrier frequencies were 1 in 369, 1 in 462, 1 in 594, and 1 in 572, respectively, predicting a birth prevalence of 1 in 543,000, 1 in 852,000, 1 in 1.41 million, and 1 in 1.31 million. gnomAD v4 demonstrated a similar overall pattern (an increase of 21% in the European group vs. 67%, 110%, and 171% in the other groups; **Supplementary Table S9**). Through the inclusion of previously unclassified variants, the carrier frequency of each group moved towards that of the European group (**Figure 4B**).

**Figure 4.**
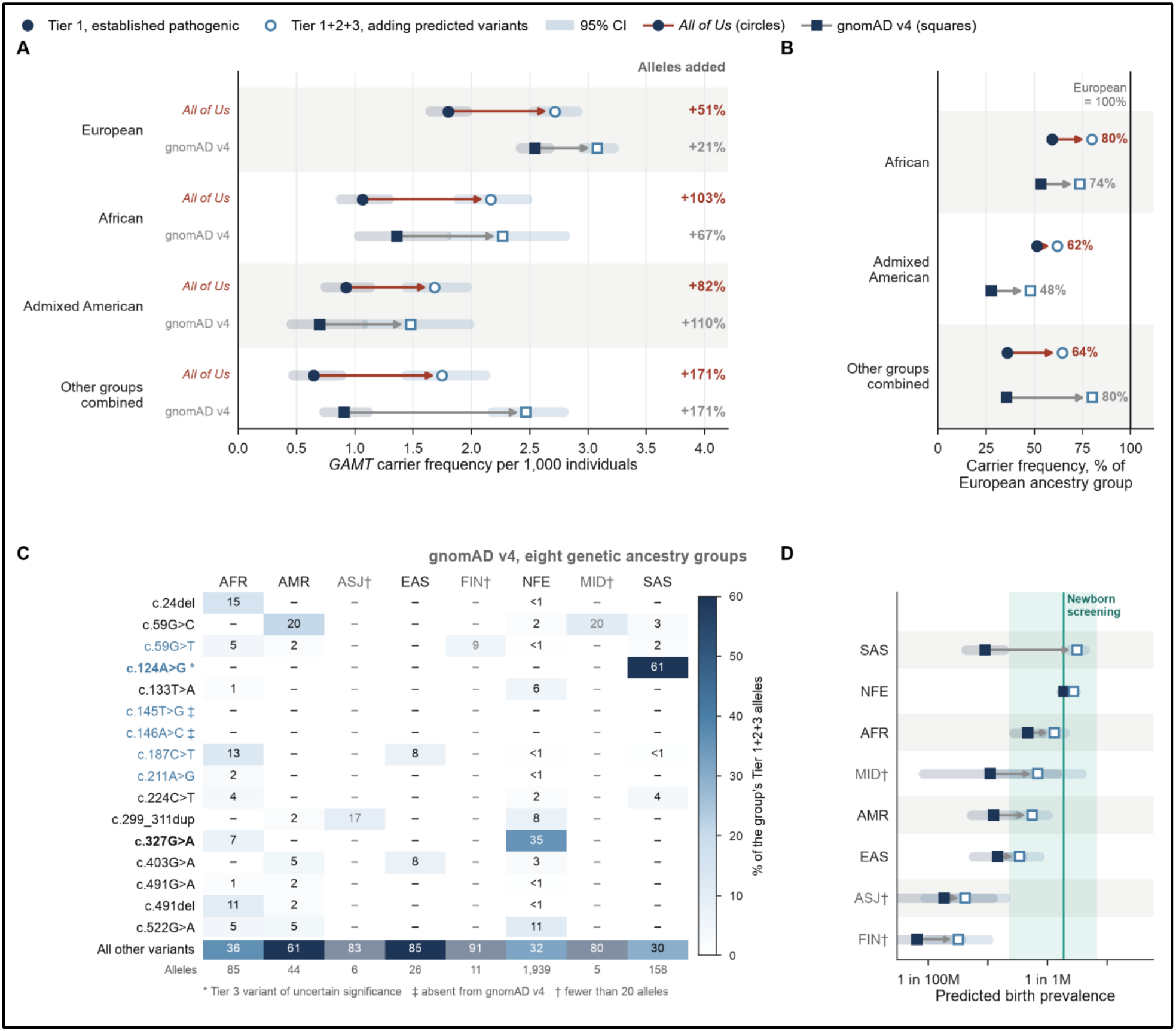
GAMT carrier frequency converges across genetic ancestry groups when variants without prior clinical classification are included. **(A)** GAMT carrier frequency per 1,000 individuals with Tier 1 (filled) and Tier 1+2+3 (open) variants in All of Us (circles) and gnomAD v4 (squares), with 95% confidence intervals. **(B)** Carrier frequency of each non-European group as a percentage of that of the European group. **(C)** Contribution of each recurrent GAMT variant, and of all other variants, to the Tier 1+2+3 alleles of the eight gnomAD v4 ancestry groups, with the number of alleles below. †, fewer than 20 alleles; *, c.124A>G, a Tier 3 variant of uncertain significance; ‡, absent from gnomAD v4. AFR, African/African American; AMR, admixed American; ASJ, Ashkenazi Jewish; EAS, East Asian; FIN, Finnish; MID, Middle Eastern; NFE, non-Finnish European; SAS, South Asian. (**D**) Predicted GAMT deficiency prevalence in each gnomAD v4 group with Tier 1 (filled) and Tier 1+2+3 (open) variants, with Wilson 95% CI; line and band, prevalence observed in newborn screening and its 95% CI. Other groups combined: East Asian, Middle Eastern, South Asian, and other or unassigned groups, combined in accordance with the *All of Us* Data and Statistics Dissemination Policy [31]. Values in accordance *All of Us* Data and Statistics Dissemination Policy [31] are provided in Supplementary Tables S8 and S9.

Tier 1 carrier frequencies in the African and admixed American groups were congruent between cohorts (gnomAD v4 vs. *All of Us*: 1 in 735 vs. 1 in 937, *p* = 0.18; 1 in 1,423 vs. 1 in 1,083, *p* = 0.31), giving pooled estimates of 1 in 869 and 1 in 1,147. In the European group, carrier frequency was higher in gnomAD v4 (1 in 393 vs. 1 in 555; *p* = 7.7 × 10^−12^), mainly due to the c.327G>A splice variant (1 in 1,107 vs. 1 in 2,435), although the difference was smaller with all three tiers (1 in 325 vs. 1 in 369; *p* = 0.003) (**Supplementary Table S9**). Across the eight gnomAD v4 groups, recurrent variants accounted for 68% of qualifying *GAMT* alleles in the non-Finnish European and 64% in the African group, but only 39% in the admixed American, 15% in the East Asian, and 9% in the South Asian groups, where a single Tier 3 variant of uncertain significance, c.124A>G p.(Met42Val), accounted for 61% (**Figure 4C**). Predicted prevalence therefore ranged from 1 in 537,000 (non-Finnish European) to 1 in 11.3 million (South Asian) with Tier 1 variants, and from 1 in 325,000 (South Asian; 1 in 2.2 million without c.124A>G) to 1 in 3.0 million (East Asian) with all three tiers (**Figure 4D**).

### A Small Number of Recurrent Variants Account for Most Pathogenic GAMT Alleles

Ten Tier 1 variants were each carried by 20 or more participants and together accounted for 69.7% of the 808 *GAMT* Tier 1 and Tier 2 alleles (**Table 2**, **Figure 5**). The most common was the exon 2 splice variant c.327G>A p.(Lys109=) (220 carriers; 1 in 2,435; 27.2% of alleles), followed by the frameshift variant c.299_311dup p.(Arg105GlyfsTer26) (1 in 7,877; 8.4%) and the nonsense variant c.522G>A p.(Trp174Ter) (1 in 9,564; 6.9%). Two of the ten, c.491G>A and c.224C>T, have conflicting classifications in ClinVar but were included in Tier 1 because they have been reported in patients. The remaining 73 variants were each carried by fewer than 20 participants and together accounted for 30.3% of alleles. Five predicted damaging missense variants were also each carried by 20 or more participants, including c.146A>C p.(Tyr49Ser) (1 in 9,397) and c.145T>G p.(Tyr49Asp) (1 in 24,346), which are absent from ClinVar and gnomAD despite allele numbers above 1.5 million (Table 2). Excluding these two variants changed the Tier 1+2+3 carrier frequency from 1 in 430 to 1 in 460 and the predicted prevalence from 1 in 740,000 to 1 in 844,000 births.

**Figure 5.**
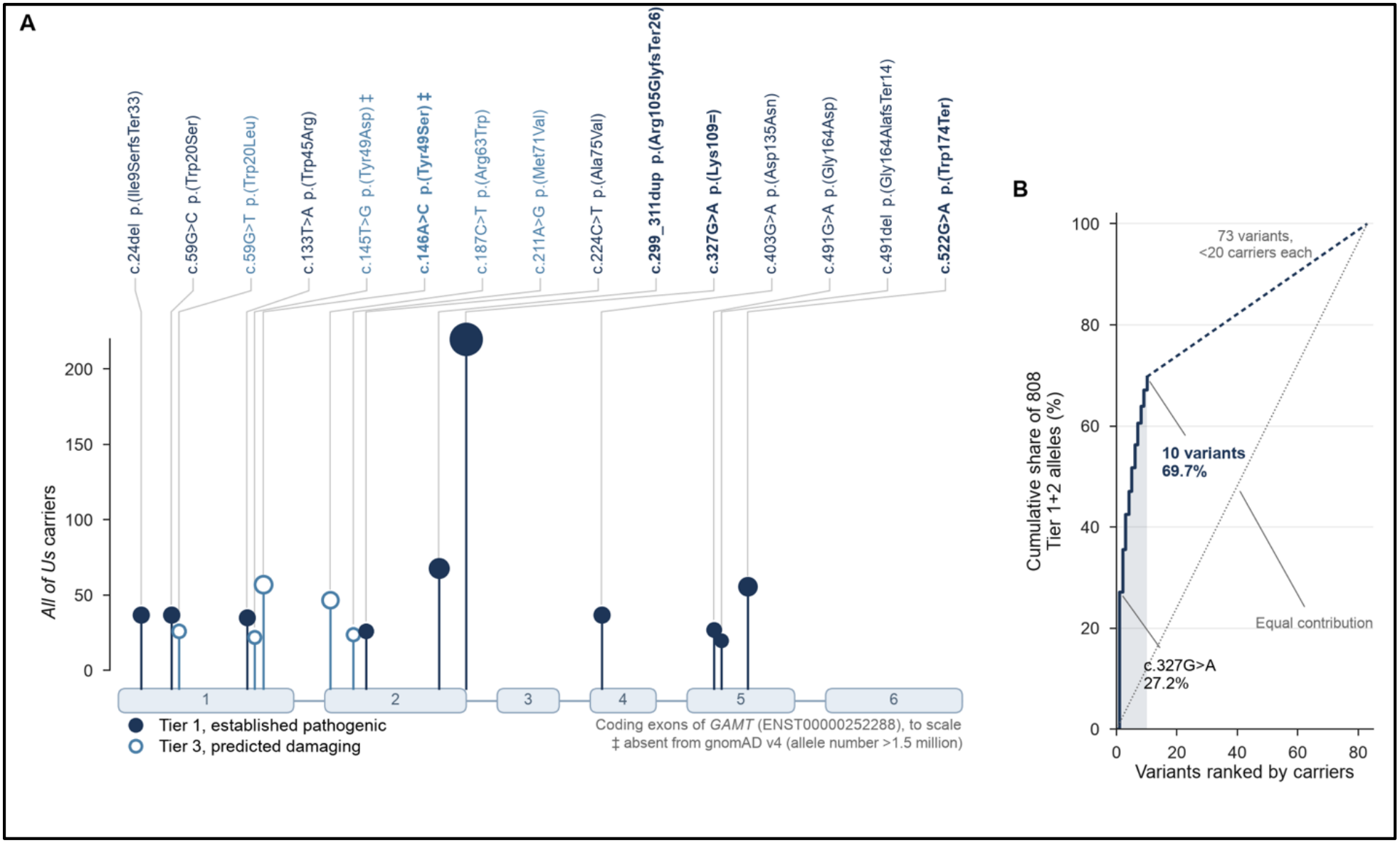
Recurrent pathogenic GAMT variants. (**A**) Variants carried by 20 or more *All of Us* participants on the coding exons of *GAMT* (ENST00000252288; exons to scale, introns at a fixed width). Stem height and marker area illustrate the number of carriers; filled dark blue circles, Tier 1; open light blue circles, Tier 3; ‡, absent from gnomAD v4 despite an allele number above 1.5 million. c.327G>A is a synonymous variant that alters splicing of exon 2. (**B**) Cumulative share of the 808 *GAMT* Tier 1 and Tier 2 alleles, with variants ranked by the number of carriers. The dashed line spans the 73 variants with fewer than 20 carriers each, whose individual counts cannot be shown; the dotted line shows equal contribution of all variants.

**Table 2.** GAMT variants carried by 20 or more All of Us participants. Percentages are of all 808 Tier 1 and Tier 2 alleles or, for Tier 3 variants, of all 1,245 alleles in Tier 1+2+3. Carrier frequency is calculated from 535,603 genotyped participants. P, pathogenic; LP, likely pathogenic; VUS, variant of uncertain significance; C, conflicting classifications of pathogenicity; †, included in Tier 1 as reported in patients with GAMT deficiency.

| **cDNA (NM_000156.6)** | **Protein** | **Consequence** | **ClinVar** | **Carriers** | **Carrier frequency** | **% of alleles** |
|---|---|---|---|---|---|---|
| c.327G>A | p.(Lys109=) | Splice region, synonymous | P | 220 | 1 in 2,435 | 27.2 |
| c.299_311dup | p.(Arg105GlyfsTer26) | Frameshift | P | 68 | 1 in 7,877 | 8.4 |
| c.522G>A | p.(Trp174Ter) | Nonsense | P | 56 | 1 in 9,564 | 6.9 |
| c.59G>C | p.(Trp20Ser) | Missense | P/LP | 37 | 1 in 14,476 | 4.6 |
| c.24del | p.(Ile9SerfsTer33) | Frameshift | P/LP | 37 | 1 in 14,476 | 4.6 |
| c.403G>A | p.(Asp135Asn) | Missense | P/LP | 37 | 1 in 14,476 | 4.6 |
| c.133T>A | p.(Trp45Arg) | Missense | P | 35 | 1 in 15,303 | 4.3 |
| c.491G>A | p.(Gly164Asp) | Missense | C † | 27 | 1 in 19,837 | 3.3 |
| c.224C>T | p.(Ala75Val) | Missense | C † | 26 | 1 in 20,600 | 3.2 |
| c.491del | p.(Gly164AlafsTer14) | Frameshift | P | 20 | 1 in 26,780 | 2.5 |
| 73 other variants |  |  |  | <20 each |  | 30.3 |
| *Tier 3 predicted damaging variants (REVEL ≥ 0.773), not in Tier 1 or Tier 2* |  |  |  |  |  |  |
| c.146A>C | p.(Tyr49Ser) | Missense | Not in ClinVar | 57 | 1 in 9,397 | 4.6 |
| c.187C>T | p.(Arg63Trp) | Missense | VUS | 47 | 1 in 11,396 | 3.8 |
| c.59G>T | p.(Trp20Leu) | Missense | C | 26 | 1 in 20,600 | 2.1 |
| c.211A>G | p.(Met71Val) | Missense | VUS | 24 | 1 in 22,317 | 1.9 |
| c.145T>G | p.(Tyr49Asp) | Missense | Not in ClinVar | 22 | 1 in 24,346 | 1.8 |

(The complete variant list, with counts of 1 to 19 masked, is provided in **Supplementary Table S5)**.

### AGAT Deficiency Is Predicted in 1 in 127 Million to 1 in 1.7 Billion Births, and GATM Carriers Have Lower Serum Creatinine

*GATM* Tier 1 variants were carried by 1 in 20,601 participants (95% CI, 1 in 30,187 to 1 in 14,060), predicting a birth prevalence of 1 in 1.7 billion (**Table 1**, **Figure 3A**). Inclusion of predicted LoF variants increased the carrier frequency to 1 in 8,116 (95% CI, 1 in 10,324 to 1 in 6,380) and the predicted prevalence to 1 in 263 million. Further inclusion of predicted damaging variants increased the carrier frequency to 1 in 5,638 (95% CI, 1 in 6,892 to 1 in 4,613) and the predicted prevalence to 1 in 127 million. *GATM* carrier frequency did not differ between *All of Us* and gnomAD v4 in any tier (*p* = 0.68, 1.0, and 0.75), and no single *GATM* variant was carried by 20 or more participants. None of the 14 dominant renal Fanconi syndrome variants were observed in either cohort, and the 1,089 carriers of rare *GATM* missense variants with health record data had rates of chronic kidney disease (10.7%) and proteinuria (3.4%) similar to all participants with health record data (11.1% and 4.0%) (**Supplementary Table S3**).

Among 270,383 participants without chronic kidney disease with serum creatinine measurements, heterozygous carriers of *GATM* Tier 1+2 variants (*n* = 34) had 9.6% lower serum creatinine than the rest of the population (95% CI, −15.6% to −3.2%; *p* = 0.004), and this association persisted with the inclusion of predicted damaging variants (*n* = 47; −7.2%; 95% CI, −12.2% to −1.9%; *p* = 0.008) (**Supplementary Table S10**). Serum creatinine did not differ in *GAMT* carriers in any tier (*n* = 382 to 634; +0.3% to +0.7%; *p* ≥ 0.40) or in female carriers of *SLC6A8* Tier 1+2+3 variants (*n* = 28; −4.1%; 95% CI, −11.1% to 3.4%; *p* = 0.27). The *GATM* Tier 1+2 difference became smaller and was no longer significant when the lower plausibility limit of 0.2 mg/dL was removed (−5.9%; *p* = 0.087) and was larger when participants with kidney disease were included (*n* = 37; −12.8%; *p* = 3.7 × 10^−4^).

### Creatine Transporter Deficiency Is Predicted to Be 18 Times More Prevalent Than GAMT Deficiency

Among 324,751 female participants, fewer than 20 carried a Tier 1 *SLC6A8* variant, 22 carried a Tier 1+2 variant (1 in 14,761; 95% CI, 1 in 22,351 to 1 in 9,749), and 51 carried a Tier 1+2+3 variant (1 in 6,368; 95% CI, 1 in 8,371 to 1 in 4,844) (Table 1). Because females carry two X chromosomes and males one, the pathogenic allele frequency is half the female carrier frequency, and every male who inherits a pathogenic allele is expected to be affected. These carrier frequencies therefore predict CTD in 1 in 29,500 (95% CI, 1 in 44,700 to 1 in 19,500) and 1 in 12,700 (95% CI, 1 in 16,700 to 1 in 9,700) male births with Tier 1+2 and Tier 1+2+3 variants, respectively, excluding *de novo* variants. The Tier 1+2 female carrier frequency was congruent with gnomAD v4 (1 in 13,393 expected; *p* = 0.76). The Tier 1+2+3 frequency was higher in *All of Us* than expected from gnomAD v4 (1 in 8,713; *p* = 0.033).

In the combined cohorts, the predicted prevalence of CTD was 1 in 27,700 male births (95% CI, 1 in 35,200 to 1 in 21,800) with Tier 1+2 variants and 1 in 15,400 (95% CI, 1 in 18,500 to 1 in 12,900) with Tier 1+2+3 variants, or 1 in 55,400 and 1 in 30,900 of all births. Both estimates are approximately 18 times the combined predicted prevalence of GAMT deficiency in the same tiers (1 in 1.02 million and 1 in 559,000 births; ratio 18, 95% CI, 14 to 24, and 18, 95% CI, 15 to 22) (**Figure 3C–D**). In the individual cohorts, the Tier 1+2 ratio was 14 (95% CI, 10 to 19) in gnomAD v4 and 30 (95% CI, 19 to 46) in *All of Us*, where *GAMT* carrier frequency is lower.

The high ratio is largely driven by predicted LoF variants, which made up 80% of *SLC6A8* Tier 1+2 alleles in gnomAD v4 but only 3% of *GAMT* alleles. With Tier 3 included, Tier 2 and Tier 3 variants made up 87% of *SLC6A8* alleles and only 24% of *GAMT* alleles (**Figure 3E**). With established pathogenic variants alone, the ratio was 3.0 (95% CI, 1.6 to 5.9) in gnomAD v4 and 3.0 to 8.5 in the combined cohorts (CTD in 1 in 185,000 to 1 in 66,100 male births). This is closer to the ratio of approximately 1.3 among reported patients (fewer than 200 with CTD and fewer than 150 with GAMT deficiency) [17].

### Sensitivity of the Estimates to Variant Classification

No sensitivity analysis in gnomAD v4 changed any predicted prevalence by more than threefold (**Supplementary Table S4**). Replacing the allele-count ceiling with the ClinGen expert panel thresholds [17] removed one *GAMT* variant, c.124A>G (predicted prevalence, 1 in 473,000 to 1 in 517,000 births), but added back *GATM* and *SLC6A8* variants removed by the ceiling, raising the Tier 1+2+3 predicted prevalence of AGAT deficiency from 1 in 141 million to 1 in 57 million births and of CTD from 1 in 17,400 to 1 in 13,500 male births. Restricting Tier 2 to high-confidence LoF variants, lowering the SpliceAI threshold to 0.2, and summing individual allele frequencies each changed the estimates by less than twofold, the largest change being the removal of the *GATM* start-loss variant c.3G>A (Tier 1+2 carrier frequency, 1 in 8,151 to 1 in 10,618).

## Discussion

Using genome sequencing data from 535,662 *All of Us* participants, with replication in 807,162 gnomAD v4 individuals, we predict that in the United States, GAMT deficiency affects 1 in 740,000 to 1 in 2.1 million births, AGAT deficiency 1 in 127 million to 1 in 1.7 billion births, and CTD 1 in 15,400 to 1 in 27,700 male births (combined cohorts). To our knowledge, these are the largest genetic estimates of the prevalence of these disorders, and they include estimates for each genetic ancestry group in a diverse United States cohort. Our *GATM* carrier frequencies are 6 to 22 times lower than the 1 in 929 estimated from the Exome Variant Server [24], which was derived from seven missense variants that reduced AGAT activity in functional assays but have not been reported in patients.

Newborn screening for GAMT deficiency is the only population based measure available to evaluate these estimates. None of our predictions differed significantly from the two cases among 1,080,551 newborns screened in Utah and New York [7, 14], and our predicted prevalence of 0.5 to 1.4 per million births agrees with the 0.5 to 2 per million estimated in the evidence review that supported the RUSP addition [7]. With *All of Us* estimates, the two observed cases were 3.9 and 3.3 times the number expected from Tier 1 and Tier 1+2 variants, respectively, but 1.4 times once predicted damaging variants were included (1.5, 1.4, and 0.9 times with gnomAD v4; **Supplementary Table S6**). Although none of these differences were significant, the pattern suggests that variants not in ClinVar or reported in patients account for part of GAMT deficiency; with only two cases, continued screening will be needed to confirm these estimates. Our *GAMT* carrier frequencies agree with the 1 in 812 from functionally characterized variants in the Exome Variant Server [20] and fall between the 1 in 1,475 from 3,000 newborn blood spots [19] and the 1 in 250 from 500 Dutch newborns [18].

*GAMT* carrier frequency was highest in the European group, driven by c.327G>A, the most common *GAMT* allele in all patients [13]. Because ClinVar classifications and published patients come disproportionately from individuals of European ancestry, adding variants without prior clinical classification increased qualifying alleles by 82% to 171% in the non-European groups but by 51% in the European group (67% to 171% vs. 21% in gnomAD v4), so estimates based on known pathogenic variants likely underestimate prevalence in non-European populations. *All of Us*, which emphasizes recruiting underrepresented populations [30], contributed approximately three quarters of the pooled African and admixed American individuals, and estimates in these groups were aligned with gnomAD v4. In the East Asian and South Asian groups of gnomAD v4, the recurrent variants that disproportionately impact patients of European ancestry accounted for less than one sixth of qualifying alleles, and the South Asian estimate included a large share of c.124A>G, a variant of uncertain significance whose South Asian frequency exceeds the expert panel threshold for strong benign evidence and which should be prioritized for functional testing. The higher European carrier frequency in gnomAD v4 may reflect the European populations sampled, as more than half of gnomAD v4 exomes are derived from the UK Biobank [44], although differences in sequencing and variant calling cannot be excluded.

The recurrent variants, including c.327G>A and the Portuguese founder variant c.59G>C [46], are the ones most often reported in patients [13], and 37 of the 58 patient variants were carried by *All of Us* participants, supporting this population-based approach. However, 73 rare variants together accounted for 30% of *GAMT* Tier 1 and Tier 2 alleles, and most Tier 2 and Tier 3 variants were absent from ClinVar. Genotyping panels limited to common variants would therefore miss many pathogenic alleles, further supporting biochemical newborn screening evaluating GAA [7], followed by full-gene sequencing rather than targeted genotyping.

*GATM* Tier 1+2 carriers had approximately 10% lower serum creatinine, whereas *GAMT* carriers did not differ. Because creatinine is formed non-enzymatically from creatine and phosphocreatine and AGAT catalyzes the rate-limiting step of creatine synthesis [6], reduced AGAT activity would be expected to lower creatinine; consistent with this, low creatinine is a feature of AGAT deficiency [6], and common variants at the *GATM* locus are associated with serum creatinine and creatinine-based estimated glomerular filtration rate (eGFR) [47, 48]. The association was based on 34 carriers and was sensitive to the lower plausibility limit, thus needing further replication; if confirmed, creatinine-based equations may overestimate eGFR in *GATM* carriers. Rare *GATM* missense variants were not associated with chronic kidney disease or proteinuria, unlike the dominant variants that cause renal Fanconi syndrome [26], none of which were observed.

In the combined cohorts, CTD was predicted to affect approximately 18 times as many births as GAMT deficiency (95% CI, 14 to 24; 14 to 30 in the individual cohorts), whereas the ratio of reported patients is ∼ 1.3 [17]. This difference largely reflects how much more is known about pathogenic variation in *GAMT* than in *SLC6A8*: in gnomAD v4, 76% of qualifying *GAMT* alleles but only 13% of qualifying *SLC6A8* alleles were established pathogenic variants (**Figure 3E**), and with established pathogenic variants alone, the ratio (3.0 to 8.5) was closer to that of reported patients. Pathogenic *SLC6A8* variants are largely individualized and ∼ 30% arise *de novo* [28, 40]. CTD is not part of newborn screening, and diagnosis requires urine creatine to creatinine measurement or brain magnetic resonance spectroscopy [27], so few variants are in ClinVar and many affected males are likely never diagnosed. No hemizygous males in gnomAD v4 carried a predicted LoF variant (0 observed vs. 11.3 expected; *p* = 1.2 × 10^−5^; **Supplementary Figure S1A**). This depletion may partly reflect the exclusion of individuals with severe pediatric disease, and their first degree relatives, from gnomAD [43], but it also suggests that most of these variants are deleterious in males. *De novo* variants, which are not captured by carrier frequency, would be expected to raise the predicted prevalence further. CTD is therefore likely underdiagnosed, although the extent cannot be determined until these variants are functionally characterized.

Predicted LoF variants in *SLC6A8* should nonetheless be interpreted with caution. In gnomAD v4, Tier 3 variants were also depleted in hemizygous males (3 observed vs. 8.1 expected; *p* = 0.04), and in all three genes predicted LoF variants were more often observed only once than synonymous variants (63% to 84% vs. 34% to 49%), consistent with purifying selection (**Supplementary Figure S1A–B**). In *All of Us*, however, 26 males were hemizygous for a Tier 1+2+3 variant (1 in 7,909), and none of the fewer than 20 with a Tier 1+2 variant and health records had intellectual disability, developmental delay, autism spectrum disorder, epilepsy, or a creatine metabolism disorder [6] (**Supplementary Tables S3 and S11**). Seventeen of the 20 variants in these males were not seen in any female, and several were in the poorly aligned GC-rich exon 1, in the last exon, or possibly misaligned from an *SLC6A8* pseudogene on chromosome 16p11 [49]. Males with CTD are also unlikely to be represented in *All of Us*, whose genomic data at the time of this study came from adult participants who consented for themselves. Excluding all variants seen in males changed the female carrier frequency slightly (Tier 1+2+3, 1 in 6,628), indicating the predicted prevalence does not depend on these calls.

The REVEL threshold affected the three genes differently (**Supplementary Figure S1C–E**). For *GAMT*, the carrier frequency at each ClinGen threshold fell within the 95% CI implied by newborn screening, whereas for *GATM*, even the lowest threshold gave a carrier frequency three times lower than the published 1 in 929 [24], and for *SLC6A8*, the female carrier frequency approached the published 1 in 4,060 [28] only at the lowest thresholds.

This study has several limitations. First, the estimates depend on ClinVar, the published literature, and computational prediction: REVEL missed all four known pathogenic *GATM* missense variants, predicted damaging variants may overestimate and Tier 1 alone underestimate carrier frequency, and some predicted LoF variants, including those escaping nonsense-mediated decay, may retain activity. Second, predicted prevalence assumes Hardy-Weinberg equilibrium and random mating and does not account for consanguinity or founder populations. Third, *All of Us* participants are adults enrolled mostly through health care systems; severely affected individuals are unlikely to be included and adult health records may miss childhood diagnoses. Fourth, combining smaller ancestry groups in the *All of Us* dataset [31] limits resolution for East Asian, Middle Eastern, and South Asian populations. Fifth, gnomAD provides only aggregate counts, and the combined *GAMT* estimates pool two cohorts whose carrier frequencies differ, largely because of the c.327G>A variant. Sixth, muscle mass, diet, and creatine supplement use, which affect serum creatinine, were not available. Seventh, some complex variants were represented as multiple calls, and the *GAMT* codon 49 variants (c.145T>G, c.146A>C, and c.147T>G), absent from gnomAD despite allele numbers above 1.5 million, may be enriched in populations underrepresented in gnomAD or may be calling artifacts. Finally, newborn screening for GAMT deficiency is the only population based comparison available and counts of diagnosed patients in the United States will continue to provide the most representative data.

In summary, in a large and diverse United States cohort, pathogenic *GATM*, *GAMT*, and *SLC6A8* variants were carried by ∼ 1 in 5,600 to 1 in 20,600, 1 in 430 to 1 in 720, and 1 in 6,400 to 1 in 14,800 females, respectively. GATM and SLC6A8 Tier 1+2 estimates were similar in gnomAD v4, whereas GAMT carrier frequency was higher, mainly due to the c.327G>A variant in European individuals. These frequencies predict AGAT deficiency in 1 in 127 million to 1 in 1.7 billion births, GAMT deficiency in 1 in 740,000 to 1 in 2.1 million births, consistent with newborn screening, and CTD in 1 in 15,400 to 1 in 27,700 male births when both cohorts are combined. A few recurrent variants account for most pathogenic *GAMT* alleles, but rare variants, many absent from ClinVar, account for 30% of all alleles, and *GATM* carriers have lower serum creatinine.

Through our analysis, CTD is predicted to be approximately 18 times as common as GAMT deficiency; however, this estimate relies largely on variants without prior clinical classification, and functional validation of *SLC6A8* variants is needed before it can inform screening policy. These estimates, overall and by genetic ancestry, provide a population baseline for GAMT deficiency newborn screening and for future evaluation of AGAT deficiency and CTD, and highlight the need for better variant classification in non-European populations to support equitable screening and carrier testing.

## Data Availability

Data from the All of Us Research Program are available to registered researchers through the All of Us Researcher Workbench (Controlled Tier Curated Data Repository version 9). Aggregate results supporting this study are provided in Supplementary Tables S1-S11. Analysis code is available at: https://github.com/abogonie/GAMT_GWAS

## Declaration of interests

Gerald Lipshutz has received financial support from the Association for Creatine Deficiencies and serves as a consultant to Astellas Gene Therapies, both in areas unrelated to this work. Aleksander Bogoniewski received a research fellowship from the Association for Creatine Deficiencies. Nicola Longo has received funding from Ultragenyx for clinical trials and consulting.

## Author contributions

Conceptualization, A.A.B., N.L.; methodology, A.A.B.; formal analysis, A.A.B.; data curation, A.A.B.; writing, original draft preparation, A.A.B.; writing, review and editing, A.A.B., N.L. and G.S.L.; visualization, A.A.B.; supervision, N.L. and G.S.L.; funding acquisition, G.S.L. All authors have read and agreed to the published version of the manuscript.

## Web Resources

*All of Us* Researcher Workbench, https://workbench.researchallofus.org/; ClinGen Criteria Specification Registry, https://cspec.genome.network/; ClinVar, https://www.ncbi.nlm.nih.gov/clinvar/; Ensembl, https://www.ensembl.org/; gnomAD, https://gnomad.broadinstitute.org/; Leiden Open Variation Database, https://www.lovd.nl/

## Disclosures

During the preparation of this work the authors used Claude Sonnet version 5.5 in order to refine language and code, and ensure all code was compliant with the *All of Us* data dissemination policy. After using this tool/service the authors reviewed and edited the content as needed and take full responsibility for the content of the publication.

## Funding

Funding for these studies was provided through a grant from the California Institute for Regenerative Medicine to G.S.L. (DISC2-14090).

## Data and code availability

Data from the *All of Us* Research Program are available to registered researchers through the *All of Us* Researcher Workbench (Controlled Tier Curated Data Repository version 9). Aggregate results supporting this study are provided in Supplementary Tables S1–S11. Analysis code is available at: https://github.com/abogonie/GAMT_GWAS

## Acknowledgments

We gratefully acknowledge *All of Us* participants for their contributions, without which this research would not have been possible. We also thank the National Institutes of Health’s *All of Us* Research Program for making available the participant data examined in this study. The *All of Us* Research Program is supported by the National Institutes of Health, Office of the Director: Regional Medical Centers: 1 OT2 OD026549; 1 OT2 OD026554; 1 OT2 OD026557; 1 OT2 OD026556; 1 OT2 OD026550; 1 OT2 OD 026552; 1 OT2 OD026553; 1 OT2 OD026548; 1 OT2 OD026551; 1 OT2 OD026555; IAA #: AOD 16037; Federally Qualified Health Centers: HHSN 263201600085U; Data and Research Center: 5 U2C OD023196; Biobank: 1 U24 OD023121; The Participant Center: U24 OD023176; Participant Technology Systems Center: 1 U24 OD023163; Communications and Engagement: 3 OT2 OD023205; 3 OT2 OD023206; and Community Partners: 1 OT2 OD025277; 3 OT2 OD025315; 1 OT2 OD025337; 1 OT2 OD025276. In addition, the *All of Us* Research Program would not be possible without the partnership of its participants.

## Notes

### Author Declarations

This study analyzed de-identified human genomic and electronic health record data from the National Institutes of Health (NIH) All of Us Research Program (Controlled Tier Curated Data Repository v9) via the Researcher Workbench, as well as publicly available aggregate summary data from gnomAD v4.1.2. All All of Us participants provided written informed consent at enrollment, and access to Controlled Tier data was granted to registered, credentialed researchers under the All of Us Data Use Agreement. Because all data were de-identified prior to researcher access, the All of Us Institutional Review Board (IRB) has determined that research conducted within the Researcher Workbench does not constitute human subjects research and does not require project-specific IRB review.

